# Protein–protein interaction network, modules, and functional enrichment of gene expression and DNA methylation signatures in war-related post-traumatic stress disorder

**DOI:** 10.64898/2026.12.27.26371455

**Authors:** Seyed Alireza Enjavi-Arsanjan, Amir Hossein Rajabi

## Abstract

**Background:** Studies of gene expression and DNA methylation in war-related post-traumatic stress disorder (PTSD) have reported numerous candidate loci, yet single-gene replication across cohorts remains low. Whether these disparate transcriptomic and epigenomic findings converge onto shared protein interaction modules has not been systematically tested without literature-mining bias.

**Methods:** Gene-level findings were extracted from 28 primary studies included in a 2025 systematic review of war-related PTSD, verified against each original publication, and harmonised to HUGO Gene Nomenclature Committee (HGNC) protein-coding symbols. We built a human protein–protein interaction (PPI) network in STRING v12.5 (combined score ≥ 0.400) after recomputing edge scores without the text-mining channel. Observed connectivity and edge counts were tested against 10,000 random and degree-matched gene sets. Hub genes were defined as nodes ranking concurrently in the top 10% by degree, betweenness, and closeness centrality. Weighted Louvain clustering (500 seeds) identified network modules, which were benchmarked against 1,000 degree-preserving random networks. Functional enrichment (g:Profiler; g:SCS adjusted *P* < 0.05) and expression, disease-association, and drug annotations (GTEx v8, Human Protein Atlas release 25, Open Targets Platform) were evaluated across the network and modules.

**Results:** Twenty-four studies contributed 127 unique protein-coding genes (79 transcriptomic, 42 epigenomic, and 6 in both layers: *BDNF*, *CREBZF*, *FKBP5*, *NR3C1*, *SENP7*, and *TMEM217*). Without text mining, 82 genes (65%) formed 175 interactions (largest connected component: 80 genes; 58 cross-layer transcriptomic–epigenomic edges), exceeding both random and degree-matched expectations (all *P* ≤ 0.0012). Five genes met all three hub criteria: *AGO2* (degree 26), *EP300* (22), *TNF* (12), *AKT1* (12), and *CREB1* (11). Louvain clustering partitioned the network into seven modules (*Q* = 0.560 vs. null mean 0.422; *P* = 0.001), including five modules of at least four genes: M1 (response to steroid hormones and ketones: *EP300*, *AKT1*, *NR3C1*), M2 (RNA silencing and translation: *AGO2*, *EEF1A1*, *RPL10A*; no enriched pathway), M3 (JAK–STAT signalling: *STAT1*, *JAK2*, *IGF1R*), M4 (long-chain fatty acid and linoleic/arachidonic acid metabolism: *CYP2C8*, *ALOX15*), and M5 (cytokine activity and interleukin-10 signalling: *IL6*, *TNF*, *IL13*). Open Targets PTSD association scores were low across the gene set (73/127 genes; median 0.012), whereas M5 was the only module in which all members had a recorded PTSD association (9/9) and high drug-candidate coverage (7/9).

**Conclusions:** Although transcriptomic and epigenomic studies of war-related PTSD rarely identify the same individual genes, their reported targets connect within a non-random modular PPI network centred on post-transcriptional (*AGO2*), chromatin-remodelling (*EP300*, *CREB1*), glucocorticoid/kinase (*NR3C1*, *AKT1*), and inflammatory (*TNF*, *IL6*, JAK–STAT) regulators.

## 1. Introduction

Post-traumatic stress disorder (PTSD) develops in a subset of individuals exposed to severe psychological trauma and is characterised by intrusive re-experiencing, avoidance, negative alterations in cognition and mood, and persistent hyperarousal [1]. While traumatic events are common in the general population [2], combat and war-related exposures carry a particularly high burden of chronic, treatment-refractory PTSD among military personnel and war-affected civilians [3]. Alongside psychiatric symptoms, war-related PTSD is frequently accompanied by hypothalamic–pituitary–adrenal (HPA) axis dysregulation, sympathetic overactivity, low-grade systemic inflammation, and elevated cardiometabolic morbidity [1, 4].

Genome-wide association studies (GWAS) have established that PTSD is polygenic, implicating common variants in synaptic, neurodevelopmental, and immune-related loci [5]. Because static DNA sequence variation alone does not capture how severe trauma produces lasting physiological changes, many investigations have examined dynamic molecular layers, primarily peripheral blood gene expression and DNA methylation [6, 7]. In combat and war-exposed cohorts, candidate-gene and genome-wide analyses have reported alterations in glucocorticoid receptor signalling genes such as *NR3C1* and *FKBP5* [8–10], stress-reactivity and cellular ageing loci such as *SKA2* and *KL* [11, 12], innate immune and nuclear factor-kappa B (NF-κB) transcriptional pathways [13–18], glutathione-dependent antioxidant enzymes [19, 20], and broad DNA methylation differences across clinical subtypes [21, 22].

Synthesising these findings across individual publications remains difficult. Primary studies of war-related PTSD differ in tissue source (whole blood, peripheral blood mononuclear cells, brain, or saliva), sample size, diagnostic instrument, symptom-cluster stratification, and analytical thresholds, which contributes to low gene-level overlap across cohorts [14, 18, 23]. In addition, genes showing differential DNA methylation in one study seldom match the differentially expressed transcripts reported in another. Within a protein–protein interaction (PPI) framework, however, perturbations affecting distinct genes across separate studies or molecular layers can still map onto shared protein complexes and signalling pathways [13, 17, 24].

A common limitation of literature-based network analyses is publication bias. Standard PPI resources include text-mining channels that disproportionately link heavily studied genes (such as *TNF*, *IL6*, or *BDNF*), inflating network connectivity and biasing hub and pathway identification toward well-known markers [25]. Evaluating whether curated disease genes form a genuinely cohesive interactome therefore requires removing text-mining edges and comparing observed network properties against degree-matched null models [26].

Here, we extracted and verified primary gene-level transcriptomic and DNA methylation findings from 28 studies of war-related PTSD compiled in a recent systematic review [23]. After harmonising all entries to approved protein-coding gene symbols, we constructed a human PPI network without text mining, tested its connectivity and modularity against random and degree-matched null distributions, identified consensus topological hubs and Louvain modules, and annotated the gene set for tissue expression, disease association, and drug evidence.

## 2. Methods

The workflow for study curation, symbol harmonisation, network reconstruction, null-model testing, module detection, and functional annotation is summarised in Figure 1.

**Figure 1.**
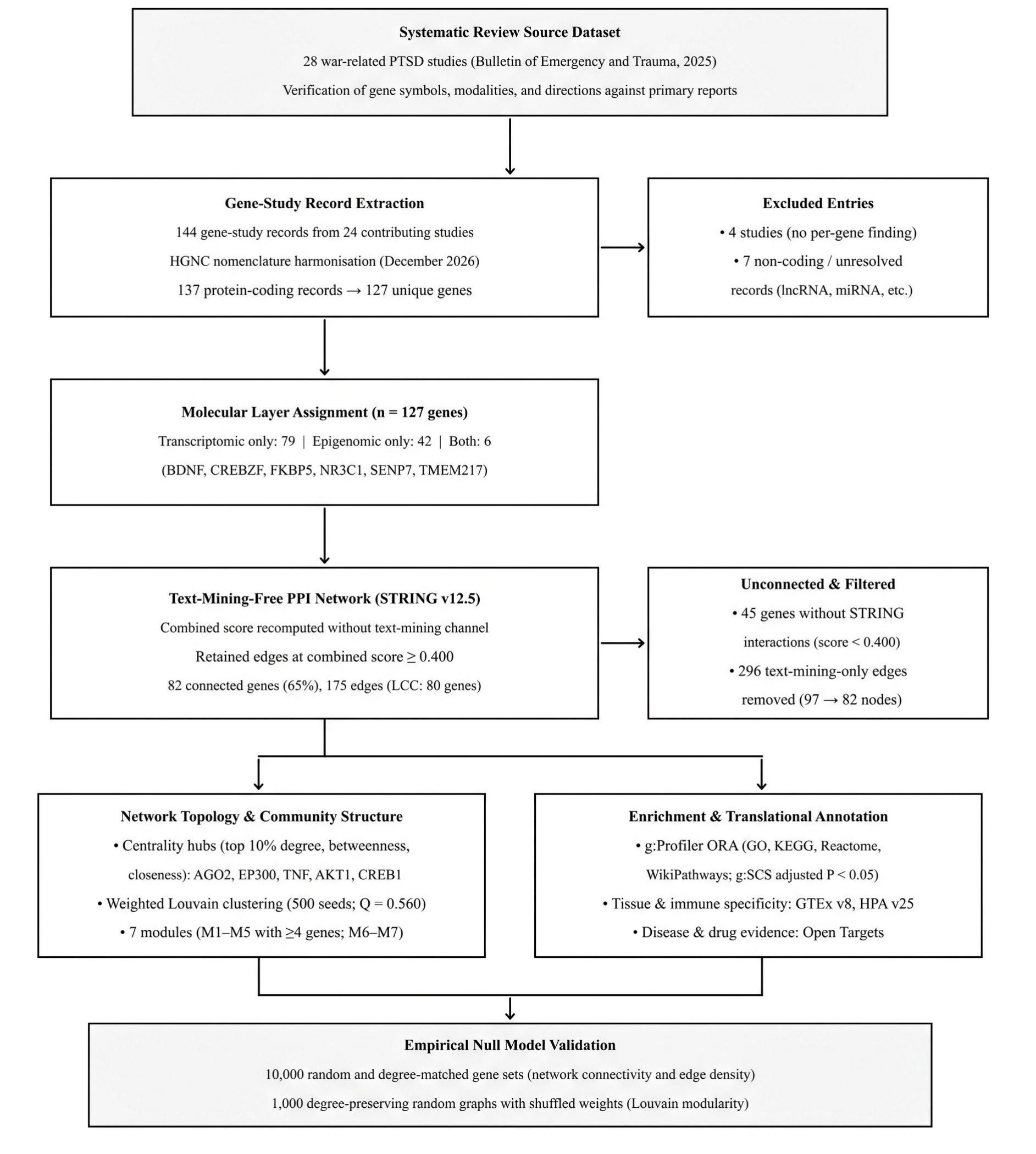
Overview of the gene curation and protein–protein interaction (PPI) network analysis pipeline. Gene-level findings from 28 war-related PTSD studies were verified against primary reports, harmonised to HGNC protein-coding symbols, mapped to a text-mining-free STRING v12.5 network, tested against random and degree-matched null models, partitioned into weighted Louvain modules, and annotated using g:Profiler, GTEx v8, Human Protein Atlas, and Open Targets.

### 2.1 Gene entities from the systematic review

The gene entities came from Table 1 of the systematic review of gene expression and DNA methylation in war-related PTSD (Bulletin of Emergency and Trauma, 2025; 28 studies) [23]. The “Genes” column was extracted study by study and checked against each primary publication, so the measured modality (expression or DNA methylation), the direction of change, and the gene symbol follow the primary report rather than the review’s summary table. Supplementary Table S2 gives the DOI of each primary study and states whether its full text or only its abstract was read. Genes reported as upregulated or downregulated were assigned to the transcriptomic layer, and genes reported as hypermethylated or hypomethylated to the epigenomic layer; a gene reported in both modalities was assigned to both layers. One methylation finding without a single uniform direction (*KL*, context-dependent genotype-by-PTSD methylation change [12]) was assigned to the epigenomic layer. Only genes named in the “Genes” column of Table 1 were extracted, and genes that a primary study mentioned elsewhere were not added. Study labels follow Table 1, except that the study listed there as Daniel 2015 is Tylee et al. (2015) [20], as named in the primary publication.

**Table 1.** Permutation tests of the war-related PTSD PPI network (10,000 random sets of 127 protein-coding genes).

| **Measure** | **Observed** | **Random sets: mean (SD)** | **Degree-matched sets: mean (SD)** | ***P* (random / degree-matched)** |
|---|---|---|---|---|
| Interactions | 175 | 29.4 (11.1) | 74.8 (14.2) | 1.0 × 10<sup>-4</sup> / 1.0 × 10<sup>-4</sup> |
| Connected genes | 82 | 34.0 (7.8) | 59.0 (6.2) | 1.0 × 10<sup>-4</sup> / 0.0012 |
| Largest component (genes) | 80 | 15.4 (9.4) | 43.9 (9.4) | 1.0 × 10<sup>-4</sup> / 3.0 × 10<sup>-4</sup> |

The extraction yielded 144 gene-study records from 24 of the 28 studies. Four studies contributed no gene. One reported risk-score modelling without per-gene findings (Wani 2024) [27]. One reported DNA-methylation biotypes and pathways and did not analyse the three genes that Table 1 lists for it (*CST3*, *PAI-1*, and *TIMP-1*; Yang et al., 2021) [22]. One measured lymphocyte glucocorticoid receptor (*NR3C1*) expression without a between-group mRNA difference and named the two genes that Table 1 lists for it (*FKBP5* and *STAT5B*) only in its introduction, as findings of earlier studies (Matić et al., 2013) [28]. The fourth study validated four reference genes (*GAPDH*, *B2M*, *ACTB*, and *POLR2A*) solely as endogenous controls for expression assays (Brkljačić et al., 2010) [29]; reference genes are stably expressed genes used to normalise measurements and are not altered by PTSD.

Symbols were harmonised to the current nomenclature of the HUGO Gene Nomenclature Committee (HGNC; complete set accessed 13 December 2026) [30], including previous symbols and aliases (for example, *DCR1* to *DICER1* and *GILZ* to *TSC22D3*). An entry counted as a protein-coding gene when it matched an HGNC locus of the group “protein-coding gene”, and only protein-coding genes entered the network analysis. We excluded entries that were not protein-coding (long non-coding RNAs, microRNAs, pseudogenes, a read-through transcript, differentially methylated regions, and uncharacterised *LOC* loci), entries that could not be resolved to one gene (TLRs, NF-κB, MAPK, GH, and the symbol *TARP*, which is not an approved HGNC symbol), and genes without a reported per-gene finding (Supplementary Table S3). Of the 144 records, 137 matched protein-coding genes, corresponding to 127 unique genes. A gene reported by several studies, or in both layers, contributed more than one record.

### 2.2 Protein–protein interaction network

The 127 genes were mapped to STRING v12.5 (*Homo sapiens*) [31] as a full STRING network, in which edges represent both functional and physical associations. Active interaction sources were experiments, curated databases, co-expression, gene neighbourhood, gene fusion, and co-occurrence. We excluded text mining so that edge support would not depend on publication volume, which favours extensively studied genes. Because downloadable STRING files do not allow the text-mining channel to be switched off directly, we recomputed the combined score from the individual channel scores of the STRING v12.5 full links file using the published STRING probabilistic combination scheme (removal of the 0.041 prior, probabilistic combination within and across channels, and re-addition of the prior) [32]. Applied to all channels, this reproduced the delivered combined score with a maximum deviation of 2.9 points of 1,000 across 300,000 random protein pairs. The recomputed scores of the retained edges are given in Supplementary Table S4. Interactions were retained at a minimum combined score of 0.400 (medium confidence), and no additional interactors were added. With text mining, the network would have comprised 97 connected genes and 471 interactions; without it, 82 connected genes and 175 interactions remained.

### 2.3 Network topology, hub genes, and modules

The network was analysed as an undirected graph weighted by the combined score without text mining. For each connected gene, we calculated degree, weighted degree, normalised betweenness centrality, closeness centrality, harmonic closeness, eigenvector centrality, and clustering coefficient, with shortest paths defined by the number of edges as in Gephi [33]; closeness was calculated within the largest connected component. Hub genes were defined as genes ranking in the top 10% of connected genes (the top 9 of 82) simultaneously by degree, betweenness, and closeness; tied genes shared a rank.

Modules were identified using the Louvain modularity-optimisation algorithm (resolution 1.0, edge weights used) [34]. Because the algorithm is stochastic, it was executed across 500 random seeds and the partition with the highest modularity (*Q*) was retained; stability was assessed using the adjusted Rand index (ARI) against the retained partition. Modules were numbered M1, M2, and so on in decreasing order of size. Modules containing at least four genes were characterised by their gene composition and layer of origin (transcriptomic, epigenomic, or both) and subjected to functional enrichment analysis.

### 2.4 Permutation tests

We tested whether the network was denser and more modular than expected by chance using permutation tests. In each of 10,000 iterations, a set of 127 genes was drawn at random without replacement from the 19,065 HGNC protein-coding genes with a STRING node, and the number of interactions, the number of connected genes, and the size of the largest connected component were recorded under the same STRING settings. A second null model drew random genes within 20 quantile bins of STRING degree matched to the observed genes, ensuring that results were not driven by highly connected proteins. For modularity, 1,000 random networks preserving the exact degree sequence were generated via double edge swaps (10 times the number of edges), edge weights were shuffled across edges, and the highest Louvain modularity across 20 seeds was recorded for each network. Empirical *P* values were calculated as (*r* + 1)/(*n* + 1), where *r* is the number of iterations with a value at least as large as observed and *n* is the number of iterations.

### 2.5 Functional enrichment analysis

Over-representation analysis (ORA) was performed in g:Profiler (version e114_eg62_p19_9dc92ac8; *Homo sapiens*) [35] using Ensembl gene identifiers. The 82 connected network genes were submitted as an unordered list, the 127 input genes as a second list, and each module containing at least four genes (M1–M5) as a separate query under identical settings. Terms were queried from Gene Ontology (molecular function [GO:MF], cellular component [GO:CC], and biological process [GO:BP]), KEGG, Reactome, and WikiPathways. The statistical background consisted of the 19,257 HGNC protein-coding genes with an Ensembl identifier, retaining only genes with at least one annotation in the respective source (effective domain sizes: 17,035 for GO:BP; 17,965 for GO:MF; 8,341 for KEGG; 10,965 for Reactome; and 8,658 for WikiPathways). Significance was assessed using the g:SCS multiple-testing correction at an adjusted *P* < 0.05, and terms containing 10 to 500 genes were reported.

### 2.6 Annotation of expression, disease association, and drug evidence

Each of the 127 genes was annotated from three public resources, accessed on 15 and 16 December 2026. Tissue expression was obtained from the Genotype-Tissue Expression project (GTEx v8) [36] as median transcripts per million (TPM) across 54 tissues, matched by GENCODE identifier; 126 genes were present in GTEx (*CFAP418* was absent). Cell-type, blood-cell, brain-region, and subcellular annotations were obtained from the Human Protein Atlas (HPA, release 25) [37], which classifies RNA expression specificity (e.g., not detected, low specificity, enhanced, or enriched). Disease association with PTSD (MONDO_0005146) and drug evidence were queried by Ensembl identifier via the GraphQL interface of the Open Targets Platform [38]. Association scores range from 0 to 1, tractability buckets indicate feasible drug modalities, and drug records list approved drugs or clinical candidates with their highest clinical stage. Module-level counts used the Louvain modules described above (Supplementary Tables S11–S13). These annotations describe general biological properties rather than PTSD-specific measurements and were not used to filter or weight the network.

### 2.7 Software

Statistical and network analyses were performed in Python 3.13 using networkx 3.7, pandas 3.0.5, numpy 2.5.3, and scipy 1.18.1. Data sources were STRING v12.5, HGNC, g:Profiler (version e114_eg62_p19_9dc92ac8), GTEx v8, HPA (release 25), and the Open Targets Platform. Node and edge tables for visualisation in Gephi 0.11.3 [33] are provided as supplementary files.

## 3. Results

### 3.1 Genes and protein–protein interaction network

The 24 contributing studies yielded 127 unique protein-coding genes: 79 were reported exclusively in the transcriptomic layer, 42 exclusively in the epigenomic layer, and 6 (*BDNF*, *CREBZF*, *FKBP5*, *NR3C1*, *SENP7*, and *TMEM217*) in both layers (Supplementary Table S1). Seven genes were reported by more than one study (*AIM2*, *BDNF*, *CREBZF*, *FKBP5*, *NR3C1*, *RPL10A*, and *SKA2*). The direction of DNA methylation differed between studies for *BDNF* (hypermethylated in one, hypomethylated in another) and *SKA2*; both directions were retained.

Of the 127 genes, 82 (65%) had at least one STRING interaction without text mining (52 transcriptomic, 26 epigenomic, and 4 dual-layer), whereas 45 genes (35%) remained unconnected. The resulting network contained 175 interactions at a combined score ≥ 0.400 (Supplementary Table S4). Of these edges, 75 linked two transcriptomic genes, 20 linked two epigenomic genes, 58 linked a transcriptomic gene with an epigenomic gene, and 22 involved a dual-layer gene. Mean node degree was 4.27. The connected network consisted of one largest connected component of 80 genes and 174 interactions (diameter 6) and one isolated pair (*PSPH* and *SPTLC1*) (Figure 2A).

**Figure 2.**
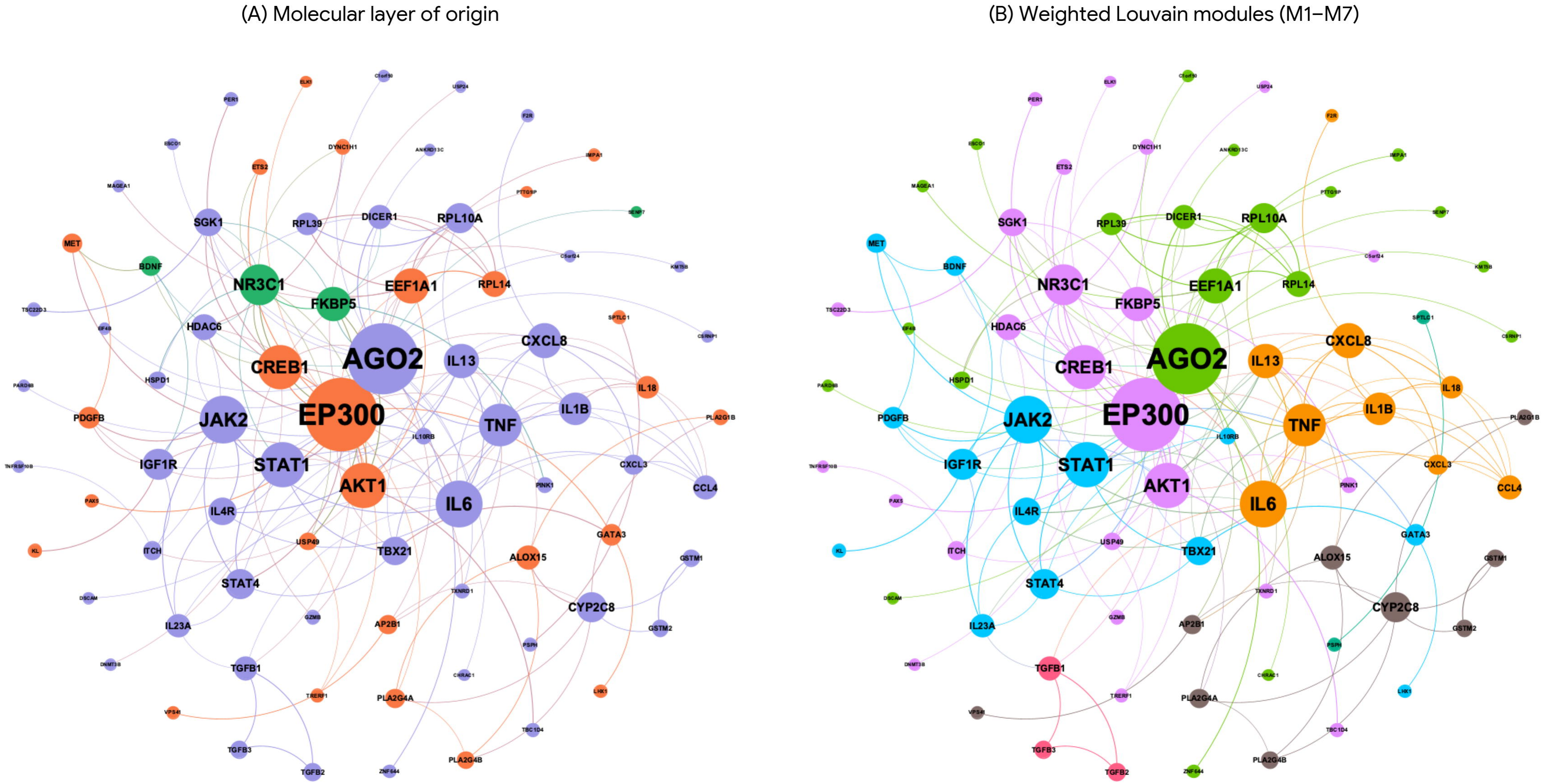
Protein–protein interaction network of the genes reported in war-related PTSD (STRING v12.5, no text mining, combined score ≥ 0.400; 82 connected genes and 175 interactions). Node size is proportional to degree in both panels. **(A)** Nodes coloured by the molecular layer in which the gene was reported: transcriptomic, epigenomic, or both. **(B)** Nodes coloured by weighted Louvain module (M1 to M7).

Permutation testing confirmed that the network was substantially denser and more cohesive than expected by chance (Table 1). The 175 observed interactions greatly exceeded both the random expectation of 29.4 (SD 11.1; maximum 102) and the degree-matched expectation of 74.8 (SD 14.2; maximum 160; both *P* = 1.0 × 10^-4^). The largest connected component (80 genes) likewise exceeded both null distributions (random mean 15.4, *P* = 1.0 × 10^-4^; degree-matched mean 43.9, *P* = 3.0 × 10^-4^). The total number of connected genes (82) also surpassed both random (34.0; *P* = 1.0 × 10^-4^) and degree-matched expectations (59.0; maximum 92; *P* = 0.0012).

### 3.2 Hub genes

Five genes ranked concurrently within the top nine by degree, betweenness centrality, and closeness centrality and were designated as consensus hub genes: *AGO2* (degree 26, betweenness 0.384, closeness 0.534), *EP300* (22, 0.346, 0.549), *TNF* (12, 0.091, 0.479), *AKT1* (12, 0.085, 0.446), and *CREB1* (11, 0.102, 0.470). *AGO2* (downregulated) and *TNF* (upregulated) originated from the transcriptomic layer, whereas *EP300* (hypomethylated), *AKT1*, and *CREB1* (both hypermethylated) originated from the epigenomic layer. *AGO2* and *EP300* ranked substantially higher than all other nodes in both degree and betweenness. *IL6* ranked third by degree (13) but eleventh by betweenness. *STAT1*, *NR3C1*, *JAK2*, and *IL13* also ranked among the top nine by degree without satisfying all three centrality criteria simultaneously (Supplementary Table S5).

### 3.3 Network modules

Louvain community detection partitioned the network into seven modules with a modularity of *Q* = 0.560, five of which contained at least four genes (Table 2; Figure 2B). Across 500 random seeds, *Q* ranged from 0.543 to 0.560, yielding seven modules in 332 runs, eight in 155 runs, and nine in 13 runs, with high partition stability (median ARI = 0.931; minimum 0.548). Observed modularity significantly exceeded that of 1,000 degree-preserving random networks (mean *Q* = 0.422, SD 0.012, maximum 0.458; *P* = 0.001). The two smallest modules were M6 (*TGFB1*, *TGFB2*, and *TGFB3*) and M7 (*PSPH* and *SPTLC1*) (Supplementary Table S6).

**Table 2.** Network modules containing at least four genes.

| **Module** | **Genes** | **Layers<br>(T / E / Both)** | **Highest-degree genes** | **Main enrichment (adjusted *P*)** |
|---|---|---|---|---|
| M1 | 24 | 13 / 9 / 2 | *EP300* (22), *AKT1* (12), *NR3C1* (11) | Cellular response to ketone, GO:BP (2.2 × 10<sup>-4</sup>); cellular response to steroid hormone stimulus, GO:BP (0.014) |
| M2 | 21 | 16 / 4 / 1 | *AGO2* (26), *EEF1A1* (8), *RPL10A* (6) | None |
| M3 | 14 | 8 / 5 / 1 | *STAT1* (11), *JAK2* (10), *IGF1R* (7) | WikiPathways inflammatory bowel disease signalling (1.5 × 10<sup>-6</sup>); KEGG JAK–STAT signalling pathway (7.1 × 10<sup>-5</sup>) |
| M4 | 9 | 3 / 6 / 0 | *CYP2C8* (7), *ALOX15* (5), *AP2B1* (4) | Long-chain fatty acid metabolic process, GO:BP (1.7 × 10<sup>-7</sup>); KEGG linoleic acid metabolism (2.2 × 10<sup>-6</sup>) |
| M5 | 9 | 8 / 1 / 0 | *IL6* (13), *TNF* (12), *IL13* (10) | Cytokine activity, GO:MF (3.5 × 10<sup>-10</sup>); Reactome interleukin-10 signalling (1.4 × 10<sup>-8</sup>) |

*Abbreviations:* T, transcriptomic; E, epigenomic; GO:BP, Gene Ontology biological process; GO:MF, Gene Ontology molecular function.

### 3.4 Functional enrichment

ORA of the 82 connected genes returned 145 significant terms of 10 to 500 genes (103 GO:BP, 19 WikiPathways, 17 KEGG, 3 Reactome, and 3 GO:MF; Supplementary Table S8). The most significant KEGG pathways were inflammatory bowel disease (14 genes, adjusted *P* = 1.2 × 10^-12^), tuberculosis (15 genes, 2.1 × 10^-7^), malaria (9 genes, 5.5 × 10^-6^), hepatitis B (13 genes, 1.4 × 10^-5^), and rheumatoid arthritis (10 genes, 7.4 × 10^-5^). Significant Reactome terms comprised interleukin-4 and interleukin-13 signalling (14 genes, 1.3 × 10^-10^), signalling by interleukins (18 genes, 1.4 × 10^-5^), and interleukin-10 signalling (7 genes, 4.8 × 10^-4^). Leading WikiPathways terms were inflammatory bowel disease signalling (11 genes, 1.4 × 10^-9^) and neuroinflammation and glutamatergic signalling (14 genes, 2.9 × 10^-7^). Leading GO terms were cytokine receptor binding (17 genes, 2.8 × 10^-10^) and positive regulation of the adaptive immune response (13 genes, 2.4 × 10^-9^). Analysis of all 127 input genes yielded 110 significant terms with the same leading pathways (inflammatory bowel disease, 7.6 × 10^-11^; interleukin-4 and interleukin-13 signalling, 9.7 × 10^-9^; Supplementary Table S9).

Module-level ORA (Supplementary Table S10) yielded significant enrichments for four of the five major modules, whereas M2 showed no significant term. M1 (*EP300*, *NR3C1*, *AKT1*) was enriched solely for GO terms related to responses to ketones, alcohol, and steroid hormones (*CREB1*, *SGK1*, *NR3C1*, *HDAC6*, *AKT1*, *ELK1*, and *TRERF1* for response to ketone, adjusted *P* = 3.3 × 10^-4^) and one WikiPathways term (prion disease pathway, 0.041), without KEGG or Reactome enrichment. M3 was enriched for KEGG JAK–STAT signalling (*STAT4*, *STAT1*, *IL23A*, *JAK2*, *IL4R*, *IL10RB*, and *PDGFB*; 7.1 × 10^-5^), WikiPathways inflammatory bowel disease signalling (6 genes, 1.5 × 10^-6^), and Reactome interleukin-20 family signalling (4 genes, 5.1 × 10^-4^). M4 was enriched for long-chain fatty acid metabolism (6 of 9 genes, 1.7 × 10^-7^), KEGG linoleic acid metabolism (*CYP2C8*, *PLA2G4A*, *ALOX15*, *PLA2G1B*, and *PLA2G4B*; 2.2 × 10^-6^), and arachidonic acid metabolism (1.1 × 10^-4^). Notably, M4 enrichment depended largely on four linoleic acid pathway genes reported together in a single study (*PLA2G4A*, *PLA2G4B*, *PLA2G1B*, and *ALOX15*). M5 was enriched for cytokine activity (8 of 9 genes, 3.5 × 10^-10^), Reactome interleukin-10 signalling (*TNF*, *IL6*, *IL1B*, *CXCL8*, *IL18*, and *CCL4*; 1.4 × 10^-8^), and KEGG cytokine–cytokine receptor interaction (8 genes, 8.7 × 10^-7^).

### 3.5 Expression, disease association, and drug evidence

Of the 127 genes, 126 had GTEx v8 tissue expression values. In HPA release 25, blood-cell RNA specificity was classified as low in 58 genes and not detected in immune cells in 31 genes, while 38 genes showed elevated immune expression (22 immune cell enhanced, 9 group enriched, and 7 immune cell enriched; Supplementary Table S11). Open Targets returned a PTSD (MONDO_0005146) association score for 73 of the 127 genes (51 of the 82 connected genes), with low scores overall (median 0.012, mean 0.029, maximum 0.142; Supplementary Table S12). Thirty genes (27 connected genes) had at least one approved drug or clinical candidate. Across modules M1 to M7, genes with a PTSD association score numbered 15/24, 9/21, 11/14, 6/9, 9/9, 1/3, and 0/2, respectively, while genes with drug candidates numbered 5, 4, 7, 1, 7, 3, and 0 (Supplementary Table S13). M5 was the only module in which every member carried a recorded PTSD association score.

## 4. Discussion

### 4.1 Cross-layer convergence in the PPI network

Single-gene replication across transcriptomic and epigenomic studies of PTSD is consistently low [14, 21]. In our curated dataset of 127 protein-coding genes from 24 war-related PTSD studies, only seven genes (*AIM2*, *BDNF*, *CREBZF*, *FKBP5*, *NR3C1*, *RPL10A*, and *SKA2*) were reported by more than one study, and only six appeared in both the transcriptomic and epigenomic layers. In addition, *BDNF* and *SKA2* showed opposite directions of DNA methylation across studies, and methylation effects in *FKBP5* and *KL* depended on genotype and symptom severity in veteran cohorts [10, 12], reflecting how single-locus epigenetic signals vary with genetic background and clinical heterogeneity [22].

When mapped onto a human PPI network without text mining, however, these genes formed a connected and modular graph. Eighty-two genes (65%) were linked by 175 interactions, with 80 genes belonging to a single connected component. This connectivity exceeded both random expectations and degree-matched null models, even after removing 296 literature-derived text-mining edges and controlling for baseline node degree [25, 26]. Fifty-eight of the 175 edges directly connected a transcriptomic gene to an epigenomic gene, and 22 involved a dual-layer gene. Thus, DNA methylation and mRNA expression changes in war-related PTSD frequently occur in interacting proteins within the same pathways rather than at the exact same locus, which helps explain why pathway-level convergence is stronger than single-gene overlap.

### 4.2 Topological hubs across regulatory and inflammatory layers

Applying a joint criterion across degree, betweenness, and closeness centrality identified five hub genes (*AGO2*, *EP300*, *TNF*, *AKT1*, and *CREB1*) spanning both molecular layers. Among these, *AGO2* (transcriptomic, downregulated) and *EP300* (epigenomic, hypomethylated) had the highest degree and betweenness values, connecting distinct regions of the network.

*EP300* encodes the histone acetyltransferase p300, a transcriptional coactivator that interacts with the glucocorticoid receptor (*NR3C1*) and cAMP-response element-binding protein (*CREB1*). Both *EP300* and *CREB1* were differentially methylated alongside *AKT1*, a serine/threonine kinase involved in neurotrophic (*BDNF*) and cell-survival signalling. Independent epigenome-wide subtyping in war-zone veterans has also identified CREB-centred pathways (dopamine–PKA–CREB and GABA–PKC–CREB) as markers distinguishing clinical PTSD biotypes [22]. Taken together, these epigenomically altered hubs point to coordinated chromatin and transcriptional regulation in response to severe trauma [1, 6].

In the transcriptomic layer, *AGO2* (Argonaute 2), a core component of the RNA-induced silencing complex (RISC), had the highest degree in the network (26 edges). Downregulation of *AGO2*, together with *DICER1* in the same module, points to altered microRNA (miRNA) processing and post-transcriptional regulation in war-related PTSD, consistent with previous findings linking reduced *DICER1* expression and miRNA dysregulation to PTSD and amygdala threat reactivity [39]. The fifth hub, *TNF* (upregulated), linked pro-inflammatory cytokine signalling to intracellular survival (*AKT1*) and transcriptional (*CREB1*, *EP300*) components, in agreement with meta-analyses showing elevated circulating TNF-α, IL-6, and IL-1β in PTSD [4].

### 4.3 Functional organisation of the five major modules

Weighted Louvain clustering divided the network into seven modules (*Q* = 0.560; *P* = 0.001) with high partition stability across 500 seeds (median ARI = 0.931). The five modules containing at least four genes corresponded to distinct biological processes:

#### Module M1 (Steroid hormone response and chromatin regulation)

M1 was the largest module (24 genes; 13 transcriptomic, 9 epigenomic, 2 both) and included *EP300*, *AKT1*, *NR3C1*, *CREB1*, *SGK1*, and *HDAC6*. Its enrichment for cellular responses to steroid hormones and ketones reflects HPA-axis and glucocorticoid receptor signalling, which is widely implicated in combat-related PTSD [8–10, 16, 28]. M1 was not enriched for a single KEGG or Reactome pathway, likely because its members span nuclear hormone receptors, histone-modifying enzymes (*EP300*, *HDAC6*), and intracellular kinases (*AKT1*, *SGK1*).

#### Module M2 (RNA silencing and protein translation)

M2 comprised 21 genes, mostly from the transcriptomic layer (16/21), led by *AGO2*, *EEF1A1*, *RPL10A*, *DICER1*, *RPL14*, and *RPL39*, several of which were dysregulated in deployed Marines and Vietnam veterans [17, 19, 20]. Although M2 was the second-largest module and contained the highest-degree hub, it showed no significant enrichment in g:Profiler. Standard over-representation analysis relies on predefined gene sets that rarely group miRNA-processing factors (*AGO2*, *DICER1*) with ribosomal and translation-elongation proteins (*EEF1A1*, *RPL10A*), illustrating how PPI clustering can detect functional assemblies missed by pathway databases.

#### Modules M3 and M5 (Cytokine signalling and JAK–STAT transduction)

Immune-related genes separated into two connected modules. M5 (9 genes; 8 transcriptomic) consisted of extracellular cytokines and chemokines (*IL6*, *TNF*, *IL13*, *IL1B*, *CXCL8*, *IL18*, *CCL4*) enriched for cytokine activity and interleukin-10 signalling. M3 (14 genes; 8 transcriptomic, 5 epigenomic) comprised cytokine receptors and downstream signal transducers (*STAT1*, *JAK2*, *STAT4*, *IL4R*, *IL10RB*, *IL23A*, *IGF1R*) enriched for the JAK–STAT pathway. These two modules align with blood transcriptome studies and mega-analyses showing innate immune and cytokine-receptor activation in combat-exposed personnel [13–18], as well as postmortem brain transcriptomic evidence of neuroimmune dysregulation in PTSD [40]. In the whole-network enrichment analysis, infectious and autoimmune KEGG terms (such as inflammatory bowel disease, tuberculosis, and rheumatoid arthritis) appeared because canonical cytokine and JAK–STAT genes are shared across those pathway annotations, whereas WikiPathways specifically identified neuroinflammation and glutamatergic signalling [41].

#### Module M4 (Fatty acid and eicosanoid metabolism)

M4 (9 genes; 6 epigenomic) was enriched for long-chain fatty acid, linoleic acid, and arachidonic acid metabolism (*CYP2C8*, *ALOX15*, *PLA2G4A*, *PLA2G4B*, *PLA2G1B*) and also contained the glutathione S-transferase genes *GSTM1* and *GSTM2*, which were identified as blood-based predictors of PTSD in deployed Marines [19, 20]. However, four of the five linoleic acid pathway genes in M4 came from a single study, so this enrichment largely reflects the gene panel selected in that report.

### 4.4 Tissue expression and translational implications

Comparing the 127 genes against GTEx v8, HPA, and Open Targets provided context for interpreting peripheral blood findings. In HPA, 38 genes showed immune-cell-enhanced or immune-cell-enriched expression, consistent with the use of whole blood or peripheral blood mononuclear cells in most war-related PTSD studies, whereas 58 genes had low tissue specificity and 31 were not detected in immune cells. Broadly expressed regulators (*EP300*, *CREB1*, *AGO2*) thus co-occur in the network with immune-restricted cytokines (*TNF*, *IL6*, *IL1B*), indicating that peripheral samples capture both immune activation and general cellular stress responses [14, 40].

Open Targets PTSD association scores were generally low (73/127 genes; median 0.012, maximum 0.142). Because Open Targets relies heavily on GWAS and rare-variant genetics [38], these modest scores reflect limited overlap between genetic risk loci [5] and genes altered at the mRNA or DNA methylation level after trauma. Across modules, M5 had the highest PTSD association coverage (9/9 genes) and drug-candidate count (7/9), followed by M3 (11/14 associated; 7/14 with drug candidates). Although anti-cytokine antibodies and JAK inhibitors have systemic side effects that limit routine psychiatric use, M5 and M3 represent the most pharmacologically tractable modules in the network for biomarker-guided studies of PTSD subgroups with elevated inflammation [4].

### 4.5 Limitations

Several limitations should be noted. First, our gene list depends on the inclusion criteria of the source systematic review [23]. The primary studies varied in tissue type (blood, brain, or saliva), PTSD diagnostic definitions, trauma type, sample size, and assay platform, and we did not adjust for these differences; therefore, presence in the network does not mean a gene is altered across all tissues or cohorts. Second, 45 of the 127 protein-coding genes (35%) had no STRING interactions after removing text mining (which reduced connected genes from 97 to 82), so the network primarily reflects better-characterised proteins. Third, STRING interactions are undirected and unsigned, meaning edges indicate physical or functional association rather than the direction of regulation, even where transcriptomic and epigenomic changes act in opposite directions. Fourth, Louvain clustering is stochastic, yielding seven to nine modules across seeds, and the small modules M6 and M7 should not be interpreted independently; similarly, M4 enrichment was driven mostly by four genes from one study. Fifth, GTEx, HPA, and Open Targets annotations are derived from general reference cohorts rather than PTSD patients. Finally, this work is computational and descriptive; non-coding RNAs, transcription factor–target interactions, metabolites, and experimental validations were not included.

## 5. Conclusion

Integrating verified gene expression and DNA methylation findings from 24 war-related PTSD studies into a text-mining-free human PPI network shows that disparate single-gene reports converge onto a statistically non-random, modular interactome. Five consensus hubs (*AGO2*, *EP300*, *TNF*, *AKT1*, and *CREB1*) and five major modules organise these molecular alterations across steroid/chromatin regulation, post-transcriptional RNA silencing, cytokine activity, JAK–STAT signalling, and fatty acid metabolism. Among these, the cytokine (M5) and JAK–STAT (M3) modules combine the strongest disease-association support with the highest drug tractability, providing concrete targets for follow-up mechanistic and biomarker-stratified studies.

## Data Availability

All curated gene lists, primary study extraction records, excluded entries, recomputed text–mining–free STRING edge tables, centrality metrics, Louvain module assignments, permutation results, functional enrichment outputs, annotations, and Gephi network files are provided in Supplementary Tables S1–S13 and the accompanying supplementary files. Analysis scripts are available at https://github.com/amirhossein-rajabi/PTSD-Network

## Declarations

### Ethics approval and consent to participate

Not applicable. This study analysed publicly available summary data from published literature and open-access databases.

### Consent for publication

Not applicable.

### Availability of data and materials

All curated gene lists, primary study extraction records, excluded entries, recomputed text-mining-free STRING edge tables, centrality metrics, Louvain module assignments, permutation results, functional enrichment outputs, annotations, and Gephi network files are provided in Supplementary Tables S1–S13 and the accompanying supplementary files. Analysis scripts are available at https://github.com/amirhossein-rajabi/PTSD-Network.

### Competing interests

The authors declare that they have no competing interests.

### Funding

This research received no specific grant from any funding agency in the public, commercial, or not-for-profit sectors.

### Authors’ contributions

SAE-A conceived the study, contributed substantially to the study design and methodology, performed the majority of data curation, network and statistical analyses, interpreted the results, prepared the figures, and drafted the manuscript. AHR contributed to data curation, data verification, analysis, interpretation of results, and critical revision of the manuscript. Both authors read and approved the final manuscript.

### Use of AI tools

During the preparation of this work, the authors used Claude (Anthropic) to assist with drafting and editing the Methods and Results sections, as well as for language editing throughout the manuscript. The authors reviewed and verified all AI-assisted text and take full responsibility for the accuracy and integrity of the content of the publication.

## Supplementary information

Supplementary Table S1 lists the genes with layer, direction of change, studies, module, and identifiers. Supplementary Table S2 provides extraction records from the 28 studies with primary DOIs and the level of text read. Supplementary Table S3 lists excluded entries and reasons. Supplementary Table S4 contains STRING interactions without text mining, and Supplementary Table S5 contains node centrality metrics. Supplementary Table S6 describes Louvain modules and Supplementary Table S7 reports permutation test results. Supplementary Tables S8–S10 present functional enrichment results for the 82 connected genes, all 127 input genes, and individual modules (M1–M5). Supplementary Table S11 contains GTEx and HPA expression and cell-type annotations, Supplementary Table S12 contains Open Targets PTSD association and drug evidence, and Supplementary Table S13 provides a module-level summary. Node and edge tables for Gephi are provided as separate files.

## Notes

### Competing Interest Statement

The authors have declared no competing interest.

### Author Declarations

The study used ONLY openly available human data that were publicly available before the initiation of the study. The gene-level findings were originally obtained from previously published primary studies of war-related post-traumatic stress disorder, as compiled in the systematic review by Rajabi et al. (2025) (https://doi.org/10.30476/beat.2025.105114.1560). The findings were verified against the original publications. Additional publicly available resources used for network construction and functional annotation included: 1. STRING v12.5: https://string-db.org/ 2. HGNC: https://www.genenames.org/ 3. g:Profiler: https://biit.cs.ut.ee/gprofiler/ 4. GTEx v8: https://gtexportal.org/ 5. Human Protein Atlas: https://www.proteinatlas.org/ 6. Open Targets Platform: https://platform.opentargets.org/ No individual-level patient data, identifiable information, or privately accessed clinical records were used. No datasets requiring an application, special authorization, or controlled-access approval were used.

## References

1. Yehuda R, Hoge CW, McFarlane AC, Vermetten E, Lanius RA, Nievergelt CM, et al. Post-traumatic stress disorder. Nature reviews Disease primers. 2015;1:15057. Epub 2015/01/01. doi: 10.1038/nrdp.2015.57. PubMed PMID: 27189040.

2. Kessler RC, Aguilar-Gaxiola S, Alonso J, Benjet C, Bromet EJ, Cardoso G, et al. Trauma and PTSD in the WHO World Mental Health Surveys. European journal of psychotraumatology. 2017;8(sup5):1353383. Epub 2017/10/28. doi: 10.1080/20008198.2017.1353383. PubMed PMID: 29075426; PubMed Central PMCID: PMCPMC5632781.

3. Hoppen TH, Priebe S, Vetter I, Morina N. Global burden of post-traumatic stress disorder and major depression in countries affected by war between 1989 and 2019: a systematic review and meta-analysis. BMJ global health. 2021;6(7):e006303. Epub 2021/07/30. doi: 10.1136/bmjgh-2021-006303. PubMed PMID: 34321235; PubMed Central PMCID: PMCPMC8319986.

4. Passos IC, Vasconcelos-Moreno MP, Costa LG, Kunz M, Brietzke E, Quevedo J, et al. Inflammatory markers in post-traumatic stress disorder: a systematic review, meta-analysis, and meta-regression. The lancet Psychiatry. 2015;2(11):1002–12. Epub 2015/11/07. doi: 10.1016/s2215-0366(15)00309-0. PubMed PMID: 26544749.

5. Nievergelt CM, Maihofer AX, Atkinson EG, Chen CY, Choi KW, Coleman JRI, et al. Genome-wide association analyses identify 95 risk loci and provide insights into the neurobiology of post-traumatic stress disorder. Nature genetics. 2024;56(5):792–808. Epub 2024/04/19. doi: 10.1038/s41588-024-01707-9. PubMed PMID: 38637617; PubMed Central PMCID: PMCPMC11396662.

6. Daskalakis NP, Rijal CM, King C, Huckins LM, Ressler KJ. Recent Genetics and Epigenetics Approaches to PTSD. Current psychiatry reports. 2018;20(5):30. Epub 2018/04/07. doi: 10.1007/s11920-018-0898-7. PubMed PMID: 29623448; PubMed Central PMCID: PMCPMC6486832.

7. Mehta D, Klengel T, Conneely KN, Smith AK, Altmann A, Pace TW, et al. Childhood maltreatment is associated with distinct genomic and epigenetic profiles in posttraumatic stress disorder. Proceedings of the National Academy of Sciences of the United States of America. 2013;110(20):8302–7. Epub 2013/05/01. doi: 10.1073/pnas.1217750110. PubMed PMID: 23630272; PubMed Central PMCID: PMCPMC3657772.

8. Yehuda R, Flory JD, Bierer LM, Henn-Haase C, Lehrner A, Desarnaud F, et al. Lower methylation of glucocorticoid receptor gene promoter 1F in peripheral blood of veterans with posttraumatic stress disorder. Biological psychiatry. 2015;77(4):356–64. Epub 2014/03/26. doi: 10.1016/j.biopsych.2014.02.006. PubMed PMID: 24661442.

9. Klengel T, Mehta D, Anacker C, Rex-Haffner M, Pruessner JC, Pariante CM, et al. Allele-specific FKBP5 DNA demethylation mediates gene-childhood trauma interactions. Nature neuroscience. 2013;16(1):33–41. Epub 2012/12/04. doi: 10.1038/nn.3275. PubMed PMID: 23201972; PubMed Central PMCID: PMCPMC4136922.

10. Kang JI, Kim TY, Choi JH, So HS, Kim SJ. Allele-specific DNA methylation level of FKBP5 is associated with post-traumatic stress disorder. Psychoneuroendocrinology. 2019;103:1–7. Epub 2019/01/04. doi: 10.1016/j.psyneuen.2018.12.226. PubMed PMID: 30605803.

11. Boks MP, Rutten BP, Geuze E, Houtepen LC, Vermetten E, Kaminsky Z, et al. SKA2 Methylation is Involved in Cortisol Stress Reactivity and Predicts the Development of Post-Traumatic Stress Disorder (PTSD) After Military Deployment. Neuropsychopharmacology : official publication of the American College of Neuropsychopharmacology. 2016;41(5):1350–6. Epub 2015/09/12. doi: 10.1038/npp.2015.286. PubMed PMID: 26361058; PubMed Central PMCID: PMCPMC4793119.

12. Wolf EJ, Logue MW, Zhao X, Daskalakis NP, Morrison FG, Escarfulleri S, et al. PTSD and the klotho longevity gene: Evaluation of longitudinal effects on inflammation via DNA methylation. Psychoneuroendocrinology. 2020;117:104656. Epub 2020/05/22. doi: 10.1016/j.psyneuen.2020.104656. PubMed PMID: 32438247; PubMed Central PMCID: PMCPMC7293549.

13. Breen MS, Maihofer AX, Glatt SJ, Tylee DS, Chandler SD, Tsuang MT, et al. Gene networks specific for innate immunity define post-traumatic stress disorder. Molecular psychiatry. 2015;20(12):1538–45. Epub 2015/03/11. doi: 10.1038/mp.2015.9. PubMed PMID: 25754082; PubMed Central PMCID: PMCPMC4565790.

14. Breen MS, Tylee DS, Maihofer AX, Neylan TC, Mehta D, Binder EB, et al. PTSD Blood Transcriptome Mega-Analysis: Shared Inflammatory Pathways across Biological Sex and Modes of Trauma. Neuropsychopharmacology : official publication of the American College of Neuropsychopharmacology. 2018;43(3):469–81. Epub 2017/09/20. doi: 10.1038/npp.2017.220. PubMed PMID: 28925389; PubMed Central PMCID: PMCPMC5770765.

15. Hollifield M, Moore D, Yount G. Gene expression analysis in combat veterans with and without post-traumatic stress disorder. Molecular medicine reports. 2013;8(1):238–44. Epub 2013/05/16. doi: 10.3892/mmr.2013.1475. PubMed PMID: 23673673.

16. Guardado P, Olivera A, Rusch HL, Roy M, Martin C, Lejbman N, et al. Altered gene expression of the innate immune, neuroendocrine, and nuclear factor-kappa B (NF-κB) systems is associated with posttraumatic stress disorder in military personnel. Journal of anxiety disorders. 2016;38:9–20. Epub 2016/01/12. doi: 10.1016/j.janxdis.2015.12.004. PubMed PMID: 26751122.

17. Mehta D, Voisey J, Bruenig D, Harvey W, Morris CP, Lawford B, et al. Transcriptome analysis reveals novel genes and immune networks dysregulated in veterans with PTSD. Brain, behavior, and immunity. 2018;74:133–42. Epub 2018/09/07. doi: 10.1016/j.bbi.2018.08.014. PubMed PMID: 30189241.

18. Rusch HL, Robinson J, Yun S, Osier ND, Martin C, Brewin CR, et al. Gene expression differences in PTSD are uniquely related to the intrusion symptom cluster: A transcriptome-wide analysis in military service members. Brain, behavior, and immunity. 2019;80:904–8. Epub 2019/05/01. doi: 10.1016/j.bbi.2019.04.039. PubMed PMID: 31039430; PubMed Central PMCID: PMCPMC6752960.

19. Glatt SJ, Tylee DS, Chandler SD, Pazol J, Nievergelt CM, Woelk CH, et al. Blood-based gene-expression predictors of PTSD risk and resilience among deployed marines: a pilot study. American journal of medical genetics Part B, Neuropsychiatric genetics : the official publication of the International Society of Psychiatric Genetics. 2013;162b(4):313–26. Epub 2013/05/08. doi: 10.1002/ajmg.b.32167. PubMed PMID: 23650250.

20. Tylee DS, Chandler SD, Nievergelt CM, Liu X, Pazol J, Woelk CH, et al. Blood-based gene-expression biomarkers of post-traumatic stress disorder among deployed marines: A pilot study. Psychoneuroendocrinology. 2015;51:472–94. Epub 2014/10/15. doi: 10.1016/j.psyneuen.2014.09.024. PubMed PMID: 25311155; PubMed Central PMCID: PMCPMC4199086.

21. Smith AK, Ratanatharathorn A, Maihofer AX, Naviaux RK, Aiello AE, Amstadter AB, et al. Epigenome-wide meta-analysis of PTSD across 10 military and civilian cohorts identifies methylation changes in AHRR. Nature communications. 2020;11(1):5965. Epub 2020/11/26. doi: 10.1038/s41467-020-19615-x. PubMed PMID: 33235198; PubMed Central PMCID: PMCPMC7686485.

22. Yang R, Gautam A, Getnet D, Daigle BJ, Miller S, Misganaw B, et al. Epigenetic biotypes of post-traumatic stress disorder in war-zone exposed veteran and active duty males. Molecular psychiatry. 2021;26(8):4300–14. Epub 2020/12/20. doi: 10.1038/s41380-020-00966-2. PubMed PMID: 33339956; PubMed Central PMCID: PMCPMC8550967.

23. Rajabi AH, Zafarabadi S, Jazi K, Moghbel Baerz M, Bahrami O, Azarinoush G, et al. Genetic Alterations in War-Related Post-Traumatic Stress Disorder: A Systematic Review. Bulletin of emergency and trauma. 2025;13(1):1–19. Epub 2025/04/30. doi: 10.30476/beat.2025.105114.1560. PubMed PMID: 40303656; PubMed Central PMCID: PMCPMC12036506.

24. Barabási AL, Gulbahce N, Loscalzo J. Network medicine: a network-based approach to human disease. Nature reviews Genetics. 2011;12(1):56–68. Epub 2010/12/18. doi: 10.1038/nrg2918. PubMed PMID: 21164525; PubMed Central PMCID: PMCPMC3140052.

25. Schaefer MH, Serrano L, Andrade-Navarro MA. Correcting for the study bias associated with protein-protein interaction measurements reveals differences between protein degree distributions from different cancer types. Frontiers in genetics. 2015;6:260. Epub 2015/08/25. doi: 10.3389/fgene.2015.00260. PubMed PMID: 26300911; PubMed Central PMCID: PMCPMC4523822.

26. Menche J, Sharma A, Kitsak M, Ghiassian SD, Vidal M, Loscalzo J, et al. Disease networks. Uncovering disease-disease relationships through the incomplete interactome. Science (New York, NY). 2015;347(6224):1257601. Epub 2015/02/24. doi: 10.1126/science.1257601. PubMed PMID: 25700523; PubMed Central PMCID: PMCPMC4435741.

27. Wani AH, Katrinli S, Zhao X, Daskalakis NP, Zannas AS, Aiello AE, et al. Blood-based DNA methylation and exposure risk scores predict PTSD with high accuracy in military and civilian cohorts. BMC medical genomics. 2024;17(1):235. Epub 2024/09/28 22:43. doi: 10.1186/s12920-024-02002-6. PubMed PMID: 39334086; PubMed Central PMCID: PMCPMC11429352.

28. Matić G, Milutinović DV, Nestorov J, Elaković I, Jovanović SM, Perišić T, et al. Lymphocyte glucocorticoid receptor expression level and hormone-binding properties differ between war trauma-exposed men with and without PTSD. Progress in neuro-psychopharmacology & biological psychiatry. 2013;43:238–45. Epub 2013/01/22. doi: 10.1016/j.pnpbp.2013.01.005. PubMed PMID: 23333536.

29. Brkljačić J, Tanić N, Milutinović DV, Elaković I, Jovanović SM, Perišić T, et al. Validation of endogenous controls for gene expression studies in peripheral lymphocytes from war veterans with and without PTSD. BMC molecular biology. 2010;11:26. Epub 2010/04/13. doi: 10.1186/1471-2199-11-26. PubMed PMID: 20380724; PubMed Central PMCID: PMCPMC2858027.

30. Seal RL, Braschi B, Gray K, Jones TEM, Tweedie S, Haim-Vilmovsky L, et al. Genenames.org: the HGNC resources in 2023. Nucleic acids research. 2023;51(D1):D1003–d9. Epub 2022/10/17. doi: 10.1093/nar/gkac888. PubMed PMID: 36243972; PubMed Central PMCID: PMCPMC9825485.

31. Szklarczyk D, Kirsch R, Koutrouli M, Nastou K, Mehryary F, Hachilif R, et al. The STRING database in 2023: protein-protein association networks and functional enrichment analyses for any sequenced genome of interest. Nucleic acids research. 2023;51(D1):D638–d46. Epub 2022/11/13. doi: 10.1093/nar/gkac1000. PubMed PMID: 36370105; PubMed Central PMCID: PMCPMC9825434.

32. von Mering C, Jensen LJ, Snel B, Hooper SD, Krupp M, Foglierini M, et al. STRING: known and predicted protein-protein associations, integrated and transferred across organisms. Nucleic acids research. 2005;33(Database issue):D433–7. Epub 2004/12/21. doi: 10.1093/nar/gki005. PubMed PMID: 15608232; PubMed Central PMCID: PMCPMC539959.

33. Bastian M, Heymann S, Jacomy M. Gephi: An Open Source Software for Exploring and Manipulating Networks. Proceedings of the International AAAI Conference on Web and Social Media. 2009;3(1):361–2. doi: 10.1609/icwsm.v3i1.13937.

34. Blondel VD, Guillaume J-L, Lambiotte R, Lefebvre E. Fast unfolding of communities in large networks. Journal of Statistical Mechanics: Theory and Experiment. 2008;2008(10):P10008. doi: 10.1088/1742-5468/2008/10/P10008.

35. Kolberg L, Raudvere U, Kuzmin I, Adler P, Vilo J, Peterson H. g:Profiler-interoperable web service for functional enrichment analysis and gene identifier mapping (2023 update). Nucleic acids research. 2023;51(W1):W207–w12. Epub 2023/05/05. doi: 10.1093/nar/gkad347. PubMed PMID: 37144459; PubMed Central PMCID: PMCPMC10320099.

36. GTEx Consortium. The GTEx Consortium atlas of genetic regulatory effects across human tissues. Science (New York, NY). 2020;369(6509):1318–30. Epub 2020/09/12. doi: 10.1126/science.aaz1776. PubMed PMID: 32913098; PubMed Central PMCID: PMCPMC7737656.

37. Uhlén M, Fagerberg L, Hallström BM, Lindskog C, Oksvold P, Mardinoglu A, et al. Tissue-based map of the human proteome. Science (New York, NY). 2015;347(6220):1260419. Epub 2015/01/24. doi: 10.1126/science.1260419. PubMed PMID: 25613900.

38. Ochoa D, Hercules A, Carmona M, Suveges D, Baker J, Malangone C, et al. The next-generation Open Targets Platform: reimagined, redesigned, rebuilt. Nucleic acids research. 2023;51(D1):D1353–d9. Epub 2022/11/19. doi: 10.1093/nar/gkac1046. PubMed PMID: 36399499; PubMed Central PMCID: PMCPMC9825572.

39. Wingo AP, Almli LM, Stevens JS, Klengel T, Uddin M, Li Y, et al. DICER1 and microRNA regulation in post-traumatic stress disorder with comorbid depression. Nature communications. 2015;6(1):10106. doi: 10.1038/ncomms10106.

40. Girgenti MJ, Wang J, Ji D, Cruz DA, Stein MB, Gelernter J, et al. Transcriptomic organization of the human brain in post-traumatic stress disorder. Nature neuroscience. 2021;24(1):24–33. Epub 2020/12/23. doi: 10.1038/s41593-020-00748-7. PubMed PMID: 33349712.

41. Dantzer R, O’Connor JC, Freund GG, Johnson RW, Kelley KW. From inflammation to sickness and depression: when the immune system subjugates the brain. Nat Rev Neurosci. 2008;9(1):46–56. Epub 2007/12/13. doi: 10.1038/nrn2297. PubMed PMID: 18073775; PubMed Central PMCID: PMCPMC2919277.

